# Surgical site infection (SSI) after laparotomy: Lessons from a pre- and post-intervention audit – Experience from a single surgical unit

**DOI:** 10.64898/2026.12.12.26370296

**Authors:** Mohamed Isthiyak Abdul Rasheed, G.D. Hannibal, Erampoo Rajasegaram

## Abstract

Surgical site infections (SSIs) remain a significant postoperative complication following laparotomy and lead to increased morbidity, prolonged hospital stays, and higher healthcare costs. The risk of infection is generally higher after emergency laparotomy than elective surgery, partly due to wound contamination, underlying comorbidities and complexity of surgical conditions.

**Objective:** To assess and compare SSI rates following elective and emergency laparotomy before and after introducing structured SSI prevention bundle in a single surgical unit.

**Methods:** This audit was conducted over two consecutive four-month periods, one before and one after implementing SSI prevention bundle based on WHO and NICE recommendations. Adult patients (≥18 years) undergoing elective or emergency laparotomy were included. Laparoscopic procedures, minor abdominal surgeries, and incomplete records were excluded from the analysis. The prevention bundle included timely administration of prophylactic antibiotics, preoperative skin antisepsis with povidone-iodine in line with the local protocol, maintenance of normal body temperature during surgery, perioperative glycaemic control, and standardized wound care. SSIs were diagnosed using CDC/NHSN criteria. Comparative analysis of pre- and post-intervention SSI rates was performed, with results expressed as percentages.

**Results:** A total of 80 patients were included (40 per cycle), comprising 25 elective and 15 emergency laparotomies in each period. Following the intervention, the SSI rate in elective cases decreased from 16% to 8%, while the rate in emergency cases fell from 46.7% to 12.5%. Overall, SSI rate declined from 27.5% pre-intervention to 12.5% post-intervention. The reduction was more pronounced in emergency cases, indicating a higher underlying risk and a greater benefit from the intervention. However, further analysis would be needed to determine whether the observed reductions were statistically significant.

**Conclusion:** The implementation of a structured SSI prevention bundle resulted in a significant reduction in postoperative infection rates for both elective and emergency laparotomies, with greater reduction observed in high-risk emergency cases. These findings highlight the routine use of evidence-based perioperative infection prevention measures to improve surgical outcomes, particularly in high-risk and resource-limited settings.

## Introduction

Surgical site infections (SSIs) are a common complication following laparotomy and can lead to prolonged hospital stays, increased healthcare costs, and increased morbidity and mortality rates ^[1,2]^. The risk of infection varies depending on the type of surgery, with emergency laparotomies generally associated with higher rates of infection compared to elective cases. Previous studies have reported that the SSI rates in emergency laparotomies can range from 25% to 40% ^[3,4,5]^, compared with around 7% to 15% after elective cases ^[6,7]^. This differential trend emphasizes the urgent need to explore and implement effective preventative strategies to reduce SSI rates and improve postoperative care.

The higher risk of SSIs following emergency surgery is likely to be multifactorial, including degree of wound contamination, complexity of surgical condition and prolong operative time ^[8,9]^. Surgical techniques may also influence infection rates; laparoscopic approaches have been associated with a lower prevalence of SSIs compared to traditional laparotomy ^[2,4]^. Moreover, the choice between primary closure and delayed closure of surgical incision has a significant impact on infection rates ^[10]^. These factors highlight the need to adapt surgical techniques and wound management to each patient’s clinical condition to minimize post-operative complications.

Although Sri Lankan data on laparotomy-specific SSIs are limited, local studies adult Patients undergoing surgeries report SSIs rates approximately 10% ^[11]^. SSIs remain a major concern in low- and middle-income countries, where limited healthcare resources can make prevention and management more challenging. Factors contributing to this high prevalence include poor adherence to infection control protocols, patient comorbidities, and the potentially rushed nature of emergency surgical interventions in resource-constrained settings ^[12,13]^. The impact of SSIs on healthcare costs highlights the need to examine infection rates in both elective and emergency surgery to identify areas for improvement and develop actionable recommendations to reduce postoperative infections.

This study aims to audit and compare SSIs rates following elective and emergency laparotomy in a Sri Lankan healthcare setting. The finding may help identify areas of improvement in infection prevention and support the adoption of global best practices to reduce SSIs and improve patient outcomes.

In Sri Lanka, the prevalence of SSIs is influenced by factors such as availability of healthcare resources, surgical expertise and compliance with infection control protocols. These infections can lead to adverse clinical outcomes, longer hospital stays and increased pressure on an already stretched healthcare system. Understanding the discrepancies in SSI rates between elective and emergency procedures can provide critical insights for healthcare providers and policymakers. Therefore, implementation of robust infection prevention measures and improved preoperative assessments could substantially reduce SSI rates, improve patient outcomes and ease the financial burden on Sri Lanka’s healthcare system ^[5]^.

### Methodology

This audit was carried out in the Surgical unit (Wards 05&17) of National hospital of Sri Lanka over two consecutive four-month periods, from June 2024 to January 2025. SSIs rates were assessed before and after the implementation of a structured surgical site infection (SSI) prevention bundle. All adult patients aged 18 years and above undergoing either elective or emergency laparotomy during these periods were included. Patients undergoing laparoscopic procedures, minor abdominal surgeries, as well as those with incomplete perioperative or postoperative records were excluded. Data were collected prospectively in both cycles using inpatient and clinic records.

The SSI prevention bundle implemented between the two audit cycles was developed in accordance with WHO and NICE guidelines. It includes timely administration of appropriate prophylactic antibiotics within 30 minutes before skin incision, preoperative skin preparation using povidone-iodine in line with institutional protocols and local availability, as an acceptable alternative to alcohol-based chlorhexidine in guideline-based practice, maintenance of normothermia throughout surgery, perioperative glycaemic control in patients with diabetics, avoidance of routine postoperative antibiotics unless clinically indicated, and standardized postoperative wound care protocols. All theater staff were briefed on the components of the SSI prevention bundle before the commencement of the second cycle. Compliance with the recommended measures was monitored informally throughout the intervention period.

SSIs were identified and classified according to the Centers for Disease Control and Prevention/National Healthcare Safety Network (CDC/NHSN) criteria as superficial incisional, deep incisional, or organ/space infections occurring within 30 days of surgery. The demographic and clinical data collected included age, gender, ASA physical status, and comorbidities, including diabetes mellitus, hypertension and other chronic illnesses. SSIs were documented in each case for both elective and emergency laparotomies in the pre- and post-intervention periods.

To facilitate direct comparison between the two audit cycles, the sample sizes in the post-intervention period were matched to those in the pre-intervention period for each surgical category. The data were analyzed to calculate the absolute risk reduction (ARR), relative risk reduction (RRR), and the number needed to treat (NNT) for each surgical category. Descriptive statistics were used to summarize continuous variables as meanwith standard deviation (SD) and categorical variables as frequencies and percentages. Differences in SSI rates between pre- and post-intervention periods were assessed by comparing proportions, with the clinical significance of the observed changes considered, particularly among high-risk patients undergoing emergency laparotomy.

## Results

A total of 40 patients were included in each audit cycle, comprising 25 elective and 15 emergency laparotomy cases. The mean age of patients undergoing elective laparotomy was 55.2 ± 18 years (range: 18–86), while those undergoing emergency laparotomy were older on average (56 ± 19.3 years, range: 20–86). The overall mean age was 55.5 ± 18.3 years. In terms of gender distribution, males comprised a higher proportion in both groups, representing 64% in elective cases and 66.7% in emergency cases, giving an overall male predominance. Females made up 36% of elective cases and 33.3% of emergency cases.

Most patients undergoing elective laparotomy were classified as ASA I–II (98%), indicating a generally lower anaesthetic risk, compared to only 70% in the emergency group, while 30% were classified as ASA III-IV, suggesting higher burden of illness among patients requiring emergency surgery. Diabetes mellitus was more common among patients undergoing emergency laparotomy (53.3%) than those undergoing elective surgery (32%). Hypertension was also reported in both groups, affecting 33.3% of emergency patients and 20% of elective patients. Other chronic illnesses were slightly more frequent in the emergency group (26.7%) compared with the elective group (16%). Overall, patients requiring emergency laparotomy appeared to have a greater burden of comorbidities.

Among patients who underwent elective laparotomy, the SSI rate decreased from 16% in the pre-intervention cycle to 8% in the post-intervention cycle (Table 1). A greater reduction was observed in emergency laparotomy cases, where the SSI rate fell from 46.7% to 20% (Table 2). Overall, the SSI rate decreased from 27.5% before the intervention to 12.5% afterwards (Table 3). These findings suggest that the implementation of the SSI prevention bundle helped reduce surgical site infections in both elective and emergency laparotomy patients, with a more marked improvement in the emergency group.

**Figure 1:**
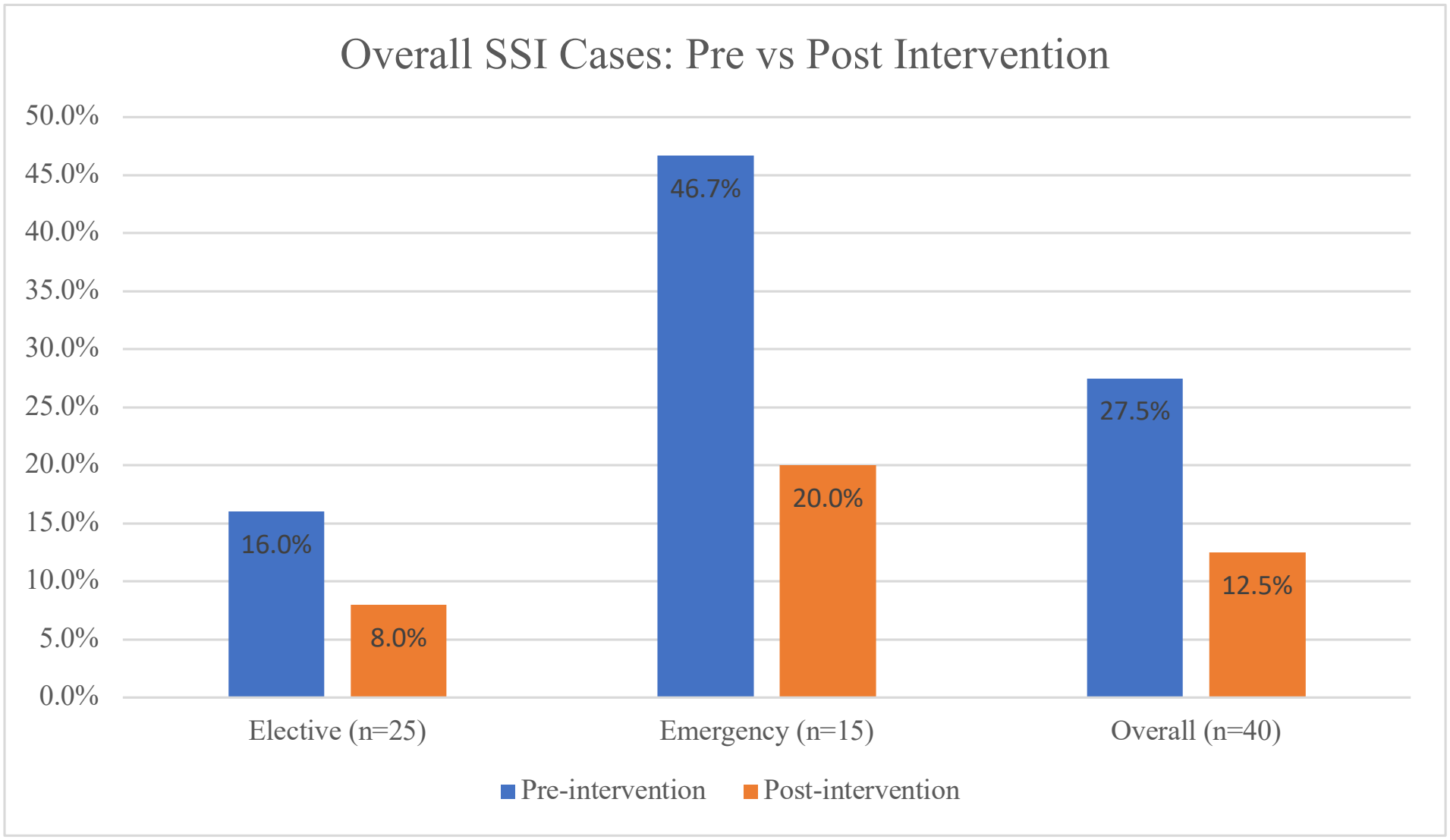
Overall SSI Cases: Pre vs Post Intervention

**Table 1:** Elective Laparotomy – Pre vs Post Intervention.

| Parameter | Pre-intervention | Post-intervention |
|---|---|---|
| Total Cases | 25 | 25 |
| SSI Cases | 4 | 2 |
| SSI Rates (%) | 16 | 8 |

**Table 2:** Emergency Laparotomy – Pre vs Post Intervention.

| Parameter | Pre-intervention | Post-intervention |
|---|---|---|
| Total Cases | 15 | 15 |
| SSI Cases | 7 | 3 |
| SSI Rates (%) | 46.7 | 20 |

**Table 3:**
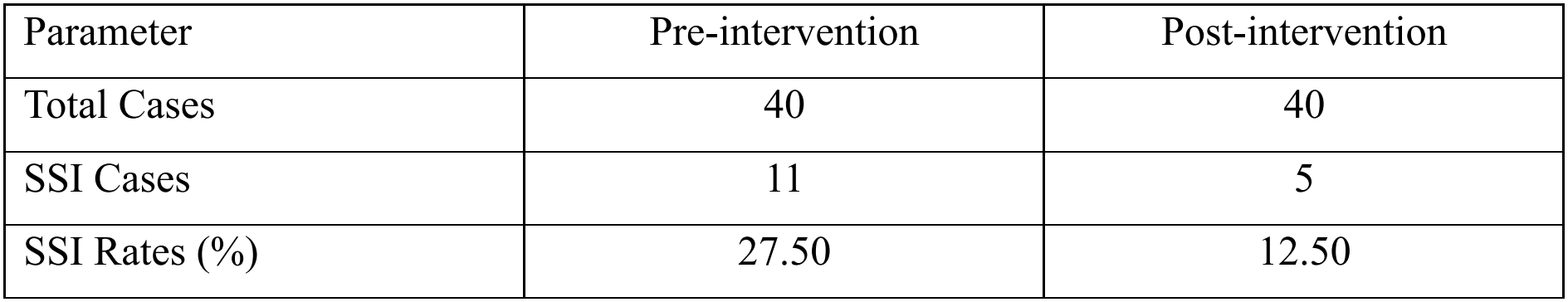
Overall SSI Rates – Pre vs Post Intervention.

| Parameter | Pre-intervention | Post-intervention |
|---|---|---|
| Total Cases | 40 | 40 |
| SSI Cases | 11 | 5 |
| SSI Rates (%) | 27.50 | 12.50 |

## Discussion

The findings from our study demonstrate a significant reduction in surgical site infection (SSI) rates following both elective and emergency laparotomy cases after the implementation of the intervention. The SSI rate in elective laparotomy cases decreased from 16% before the intervention to 8% afterwards. A greater reduction was seen in emergency cases, from 46.7% to 20%. Overall, the SSI rate declined from 27.5% in the pre-intervention period to 12.5% after the intervention. These findings are in line with existing literature suggesting that structured interventions can effectively lower the incidence of SSIs in surgical settings ^[24]^.

Elective laparotomy has been consistently associated with lower rates of SSIs than emergency procedures. In our study, the pre-intervention SSI rate for elective laparotomy was 16%. These findings highlight the need to strengthen infection prevention practices. Differences in burden of comorbidities, degree of wound contamination, operative practices and adherence to preventive measures may contribute to variations in SSI rates between institutions. The findings of Aghdassi et al. study emphasized that controlled surgical environments contribute to lower (5%) infection rates in elective surgeries ^[15]^.

Similarly, Alkaaki et al. reported that emergency open surgical approaches, inherently carry higher risks for SSI due to potential contamination and the complexity of cases ^[16]^. This is consistent with our findings, as the emergency group had a significantly elevated SSI rate (46.7%) before the intervention.

The demographic data revealed that patients undergoing emergency laparotomy were older on average than those undergoing elective surgery. It resonates with the literature indicating that advancing age is a known risk factor for SSIs, likely due to reduced physiological reserve and increased comorbid conditions ^[17]^. In our study, diabetes mellitus and other underlying health conditions were more common among patients undergoing emergency laparotomy. These findings are consistent with previous studies demonstrating an association between chronic health conditions and an increased risk of SSI ^[18]^.

Regarding the physical status, most patients (98%) undergoing elective laparotomy were classified as ASA I-II, whereas lower proportion of patients in the emergency group. This suggest that patients who require emergency laparotomy carries higher burden of comorbidities. This is consistent with reports by Anjum et al., where higher ASA classes correlate with an increased risk of postoperative complications, including SSI ^[19]^.

The reduction of SSIs observed in both elective and emergency laparotomy case after the intervention may be attributed to enhanced structed infection prevention practices, sterilization techniques and the implementation of a standardized wound care bundle. Similar approaches have been discussed by Phelan et al. as important strategies to reduce the risk of SSIs ^[20]^. Following the intervention, the SSI rate in elective cases decreased to 8% emphasizing that even minor adjustments in surgical practices can lead to substantial improvements in patient outcomes. This align with the finding of Boland et al., who highlighted the benefit of systemic approaches to manage surgical care bundles have been associated with significant declines in SSI rates ^[21]^.

Overall, the SSI rate in our study decreased from 27.5% before intervention to 12.5% afterwards. This improvement is consistent with the findings of Al-Sawat et al., who highlighted the impact of improved perioperative strategies effectively reducing the risk of SSIs ^[22]^. Emergency laparotomy is generally associated with a higher risk of SSIs (rate 15-25%). In our study, the SSI rate in emergency cases decreased from 46.7% to 20% after intervention. These findings highlight the potential benefits of ongoing quality improvements programs and strict adherence of infection prevention strategies ^[23]^.

Our study findings indicate that SSI rates among patients undergoing emergency laparotomy procedures, can be reduced effectively through systematic structured approaches and wound care initiatives. These data are consistent with existing literature, which highlight the ongoing challenge of managing postoperative infections and suggest potential improvements in surgical practices to yield better patient outcomes.

Future efforts should continue to address the underlying risk factors and recognize patient’s comorbidities and surgical urgency to reduce SSI rates and improve outcomes in both elective and emergency laparotomy patients.

## Conclusion

This audit demonstrates that introducing a structured SSI prevention bundle into surgical practice was associated with a reduction in infection rates following both elective and emergency laparotomy. Introduction of standardized infection prevention bundle, including timely administration of antibiotics, proper skin preparation and maintenance of perioperative normothermia and appropriate postoperative wound care, has contributed to a substantial reduction in SSI rates, especially among patients undergoing emergency laparotomy. These interventions are relatively simple, cost-effective and can be adaptable to the available resources and challenges faced by healthcare systems in low- and middle-income countries. Regularly monitoring adherence to these protocols can enhance patient safety, reduce postoperative morbidity and alleviate the financial burden on the healthcare system.

Although several international guidelines recommend alcohol-based chlorhexidine because of its prolonged residual antimicrobial activity and evidence from earlier meta-analyses have suggested that it may reduce SSI rates. However, more recent randomized trials have demonstrated that alcoholic povidone-iodine may be non-inferior in preventing surgical site infections. Nevertheless, povidone-iodine remains a widely used alternative, particularly in many low- and middle-income healthcare settings ^[24]^.

## Data Availability

All data produced in the present work are contained in the manuscript

## Acknowledgements

The authors would like to acknowledge the surgical team and nursing staff of Wards 05 and 17 at the National Hospital of Sri Lanka for their cooperation and support during the audit. We also thank all healthcare professionals involved in implementing the surgical site infection prevention measures.

## Ethical Statements

This study was conducted as a clinical audit using routinely collected patient data to evaluate and improve clinical practice. Formal ethical approval was not required, as the project was classified as a clinical audit in accordance with local institutional policies. Patient confidentiality was maintained throughout the audit, and data were handled securely.

